# Metabolic and Oxidative Stress Biomarkers Associated with Patient-Reported Symptom Severity in Myalgic Encephalomyelitis/Chronic Fatigue Syndrome: A Pilot Analysis Highlighting β-Aminoisobutyric Acid (BAIBA)

**DOI:** 10.64898/2026.12.23.26371326

**Authors:** Irina Rozenfeld, Sejal Jain, Violetta Renesca, Mathan Kannayan, Vanessa D’Amario

**Affiliations:** Institute for Neuro-Immune Medicine; Dr. Kiran C. Patel College of Osteopathic Medicine; H. Wayne Huizenga College of Business and Entrepreneurship; Dr. Kiran C. Patel College of Allopathic Medicine Nova Southeastern University, Fort Lauderdale, FL

**Keywords:** Myalgic Encephalomyelitis/Chronic Fatigue Syndrome, Metabolomics, Oxidative Stress, *β*-aminoisobutyric acid (BAIBA), Potassium, 8-OHdG, Patient-Reported Outcomes

## Abstract

**Background:** Myalgic Encephalomyelitis/Chronic Fatigue Syndrome (ME/CFS) is characterized by disabling fatigue, post-exertional malaise, arthralgia, myalgia, and cognitive dysfunction as debilitating symptoms. Prior work has suggested abnormalities in energy metabolism and oxidative stress markers. The purpose of this patient-centered project was to evaluate associations between a broad biomarker panel (metabolic, nutritional, oxidative stress, and toxic exposure markers) and patient-reported outcomes in a ME/CFS pilot cohort.

**Methods:** The dataset collected information from 28 individuals diagnosed with ME/CFS (mean age 41.7 ± 8.6 years; 16 female / 12 male; mean BMI 23.9 ± 5.1kg/ m^2^). Eighteen outcomes were available, including Multidimensional Fatigue Inventory (MFI; 5 domains), SF-36 (8 domains), Hospital Anxiety and Depression (HAD; 2 domains), and additional symptom scores. For each biomarker, univariate linear regressions were fit; false discovery rate (FDR) correction (Benjamini–Hochberg) was applied within outcome domains (*q* = 0.05). Biomarkers with comparatively low missingness were considered in stepwise multivariable models, with robustness assessed using leave-one-out (LOO) selection stability.

**Results:** Across univariate analyses, *β*-aminoisobutyric acid (BAIBA) showed the only association surviving FDR correction, with lower BAIBA associated with higher MFI Reduced Motivation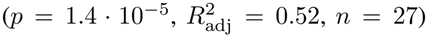. Potassium demonstrated nominal associations across correlated mental-health-related outcomes (MFI Mental Fatigue, HAD Depression, SF-36 Emotional Well-Being, and Mental Health Summary).

**Conclusions:** In this pilot project, evaluating cohort of patients with ME/CFS, exploratory analysis showed BAIBA association with motivational fatigue after multiple-testing correction. Potassium showed consistent signals across mental-health and fatigue constructs. These results motivate confirmatory analyses in larger cohorts with harmonized biospecimen protocols and prospective symptom measurement.

## 1. Introduction

Myalgic Encephalomyelitis/Chronic Fatigue Syndrome (ME/CFS) is a chronic, disabling condition characterized by persistent, unexplained debilitating fatigue lasting at least six months with an accompanying range of constitutional symptoms including post-exertional malaise, sleep and cognitive dysfunction, chronic pain, thermoregulatory intolerance, autonomic and gastrointestinal disturbances, fever, chills, night sweats, and immune symptoms such as recurrent sore throat [1]. ME/CFS is a multisystem disorder affecting an estimated 0.8-2.2% of the US population (approximately 836,000-2.5 million individuals). The condition is associated with profound and sustained functional impairment, with approximately 75% of patients who are not able to regularly work and 10-25% remaining homebound or bedbound [2, 3]. Health-related quality of life is significantly reduced across all domains, with physical functioning approximately one standard deviation below population norms and lower than that observed in other chronic diseases such as multiple sclerosis [3, 4]. These impairments are often persistent, with patients reporting a median of approximately thirty ongoing symptoms [5].

Converging evidence from recent comprehensive reviews has identified disruptions across multiple interconnected biological systems in ME/CFS, including immune dysregulation, chronic inflammation, altered energy metabolism, mitochondrial dysfunction, oxidative stress, gut microbiome dysbiosis, and skeletal muscle pathology [6].

Severe disability and reduced functional capacity may contribute to the development of nutritional deficiencies that further impair metabolic homeostasis. Amino acids, vitamins, and minerals function as essential enzymatic cofactors regulating key pathways such as the citric acid cycle and cellular energy production, and deficiencies in B vitamins, magnesium, zinc, L-carnitine, and coenzyme Q10 have been documented in ME/CFS [7].

ME/CFS is characterized by altered inflammatory signaling, with meta-analysis demonstrating elevated tumor necrosis factor-*α*, interleukin-2, interleukin-4, transforming growth factor-*β*, and C-reactive protein [8]. Specific inflammatory markers can correlate with distinct symptom domains, including cognitive impairment and musculoskeletal pain, and show sex-specific patterns [9]. Such inflammatory dysregulation may further disrupt metabolic homeostasis, thereby complicating the interpretation of nutritional biomarkers.

Consistent with this integrative framework, recent multi-omics investigations provide further insight into the metabolic alterations observed in ME/CFS. AI-driven studies integrating gut metagenomics, plasma metabolomics, and immune profiling have identified altered microbial metabolism, disrupted lipid and bile acid profiles, and increased inflammatory T-cell responses [10]. Cerebrospinal fluid analyses indicate dysfunction in the serine-folate-glycine pathway, elevated sphingomyelins, and disrupted one-carbon metabolism [11]. ME/CFS also demonstrates significant metabolic heterogeneity, with biomarker profiles varying across patient subsets and disease duration [12].

At the cellular level, accumulating evidence further supports mitochondrial dysfunction and impaired bioenergetics in ME/CFS. Ultra-high-field neuroimaging has identified elevated lactate concentrations in the anterior cingulate cortex, indicative of bioenergetic stress [13].

Consistent with impaired bioenergetics, oxidative stress has emerged as a central feature of ME/CFS pathophysiology. Oxidative stress is also observed in related conditions such as Long COVID, with recent multi-modal studies demonstrating elevated reactive oxygen species in memory lymphocytes, aberrations in glutathione clearance pathways, decreased mitochondrial superoxide dismutase, and glutathione peroxidase 4-mediated lipid oxidative damage [14]. Elevated markers of DNA oxidative damage, including 8-hydroxy-2’-deoxyguanosine (8-OHdG), and increased lipid peroxidation products have been consistently reported in ME/CFS patients [15].

Glutathione, a principal intracellular antioxidant and regulator of redox homeostasis, shows complex alterations in ME/CFS. Depletion of reduced glutathione (GSH), accumulation of its oxidized form (GSSG), and an increased GSSG/GSH ratio indicate heightened oxidative stress and compromised detoxification capacity [16]. Evidence suggests tissue-specific differences, with peripheral blood lymphocytes showing elevated glutathione levels that may reflect compensatory responses to oxidative stress [14], whereas brain glutathione, measured by 3T and 7T magnetic resonance, is reduced in the occipital and anterior cingulate cortex and is associated with greater physical disability [17, 18].

Despite this extensive literature, many studies have focused primarily on case-control comparisons, implicitly treating ME/CFS as a binary condition. However, emerging evidence demonstrates heterogeneity within ME/CFS, including distinct metabolic phenotypes, severity-dependent bioenergetic patterns, and different immunological profiles between mild, moderate, and severe disease presentations [12]. While biomarker panels can distinguish ME/CFS from healthy controls with >90% accuracy, classification of disease severity remains challenging (45% accuracy), suggesting that symptom burden may represent a graded phenotype not fully captured by current biomarker approaches [19].

Flow-cytometry immunological profiling was compared from mild/moderate versus severe ME/CFS patients. Concentrations of specific inflammatory proteins are observed in the two groups, suggesting that biomarker concentrations scale with disease impact and may reflect distinct pathophysiological processes across varying levels of severity [20].

Accordingly, modeling symptom burden as a graded phenotype and evaluating associations between biomarker concentrations and disease severity may provide complementary insight into mechanisms underlying more disabling disease presentations and support improved patient stratification.

In this study, we examine whether symptom severity in ME/CFS is associated with the concentrations of metabolic, nutritional, and oxidative stress-related biomarkers. Given the pilot sample size, broad biomarker panel, and numerous symptom severity outcomes, this study is designed as an exploratory, hypothesis-generating analysis rather than a confirmatory biomarker investigation. The objective is to identify candidate metabolic and oxidative-stress-related signals that can potentially inform future mechanistic and replication studies.

## 2. Methods

### 2.1 Study Design and Participants

This pilot observational study was designed to examine the associations between symptom severity and biochemical biomarkers in patients with ME/CFS. The study was conducted at an academic center in the southeastern United States and was approved by the institutional review board. All subjects met established diagnostic criteria for ME/CFS and underwent clinical screening prior to enrollment.

Participants were adults (18-55 years) diagnosed with ME/CFS according to the Canadian Consensus Criteria [21], with a stable management regimen for at least two months prior to enrollment. When medically appropriate, participants discontinued non-essential medications, supplements, and fortified foods for two weeks before sample collection. Exclusion criteria included acute symptom exacerbation, active comorbid conditions, ongoing changes in medical management, use of specified medications (*e*.*g*., antibiotics, corticosteroids), or evidence of significant renal, hepatic, cardiac disease, or active malignancy.

### 2.2 Self-Reported Symptom Severity and Functional Health Measures

Symptom burden, functional impairment, and related domains were assessed using four validated self-report questionnaires, from which 18 metrics were derived. These instruments were selected to capture complementary dimensions of the clinical presentation of ME/CFS, encompassing physical, cognitive, psychological, and social aspects of health.

The ***Multidimensional Fatigue Inventory*** (MFI) [22] characterizes fatigue across five dimensions, including general fatigue, physical fatigue, mental fatigue, reduced activity, and reduced motivation.

The ***Short Form-36 Health Survey*** (SF-36) [23] provides a broader assessment of health related quality of life across physical and mental domains. Eight metrics are derived directly from the questionnaire, while two additional summarize the physical and mental metrics.

The ***Hospital Anxiety and Depression Scale*** (HAD) [24] is administered to evaluate symptoms of anxiety and depression and characterize emotional status.

The ***Brief Pain Inventory*** (BPI) is used to assess pain severity and pain-related interference with daily activities, such as physical activity, mood, sleep, and social interaction [25].

The questionnaires differ in both domain specificity and temporal scope. While some measures primarily capture physical or psychological symptoms, others reflect the interplay between these dimensions and their impact on daily functioning. Furthermore, the BPI captures pain interference over the preceding 24 hours, whereas the HADs and several SF-36 domains refer to the preceding week and four weeks, respectively. The MFI assesses participants’ recent experiences of fatigue without specifying a fixed recall period. These differences in temporal resolution are particularly relevant when interpreting associations between self-reported measures and biochemical biomarkers obtained at a single time point.

A detailed description of each questionnaire, including individual items, response scales, and the derivation of the 18 metrics used in the analysis, is provided in Appendix A.

### 2.3 Biochemical Assessments

Biochemical profiling is performed using a commercially available test (GENOVA Diagnostic), which provides a standardized multi-domain assessment of nutritional, metabolic, and oxidative stress-related biomarkers. The panel integrates measurements from urine, plasma, serum, whole blood, and red blood cells to characterize metabolic function, antioxidant capacity, fatty acid composition, amino acid profiles, micronutrient status, and selected markers for environmental exposure. Urinary organic acids were used to assess markers of malabsorption, bacterial and fungal dysbiosis, carbohydrate and fatty acid metabolism, citric acid cycle intermediates, mitochondrial energy metabolism, neurotransmitter turnover, vitamin dependent metabolic pathways, and detoxification processes. Plasma amino acid profiling included essential and non-essential amino acids, urea cycle intermediates, and metabolites related to B-vitamin status and dietary protein intake. Red blood cell fatty acid composition was assessed to quantify omega-3, omega-6, omega-9, saturated, and monounsaturated fatty acids, as well as indices related to desaturase activity and cardiovascular risk. Oxidative stress and antioxidant capacity were evaluated using whole-blood glutathione, urinary lipid peroxidation products and 8-hydroxy-deoxyguanosine (8-OHdG), plasma coenzyme Q10, and serum vitamin D. Elemental analysis of red blood cells was used to measure essential trace elements and selected toxic metals. A total of 125 biomarkers were measured.

### 2.4 Statistical Analysis

For each biomarker, univariate linear regression models are first fitted to assess associations with symptom severity measures. Analyses are conducted only for biomarker-outcome pairs with at least five available observations. Given the large number of statistical tests performed (125 per self-assessment metric), the false discovery rate (FDR) is controlled using the Benjamini-Hochberg procedure at *q* = 0.05. FDR correction is applied separately to each self-assessment outcome domain to limit false discoveries while maintaining interpretability across related clinical constructs. This correspond to an adjusted p-value threshold of *p* < 8 · 10^−4^.

To assess the sensitivity of the identified associations to extreme biomarker values, univariate analyses are conducted under two scenarios: (i) a baseline analysis using all available observations and (ii) an analysis following outlier exclusion based on the interquartile range (IQR). Association meeting small *p*-value in both scenarios and exhibiting a consistent direction of effect were considered robust to IQR-based outlier exclusion.

In a second stage, we apply stepwise multivariable linear regression to further evaluate biomarker-symptom associations identified in the univariate analyses. Only biomarkers with relatively low levels of missing data were considered for inclusion. The stepwise procedure is used to identify parsimonious adjusted models accounting for the joint contribution of multiple biomarkers. Given the limited sample size, adjusted models were restricted to a maximum of two biomarkers. This constraint was imposed to reduce the risk of overfitting, ensure model stability, and maintain interpretability in this pilot analysis.

To assess the robustness of identified associations, we perform a leave-one-out (LOO) cross-validation for each biomarker-self-assessment associations emerging as relevant in the univariate linear regression stage. Model stability is evaluated by examining the consistency of biomarker selection across LOO iterations, as well as variability in regression coefficients and adjusted *R*^2^ score.

The univariate linear regression analysis was performed in Python using the `statsmodels` package, while the multistep analysis with LOO was conducted in JMP. All visualizations were generated in Python. The code and analysis are available on GitHub: https://github.com/vanessadamario/mecfs-metabolic-symptom-associations.

## 3 Results

The dataset includes 28 patients diagnosed with CFS/ME. The mean age of the cohort is 41.7 ± 8.6 years, with 16 females and 12 males. The mean Body Mass Index (BMI) is 23.9 ± 5.1kg/m^2^. Biomarker data contain missing values across multiple variables. Descriptive statistics for patient-reported outcome metrics and biomarkers selected across statistical tests are reported in Appendix B.

The SF-36 Role-Physical Score was excluded from the regression analysis due to near-zero variance, as 26 of the 28 participants reported a score of 0, making the metric uninformative for association testing and reducing the number of symptom severity measures from 18 to 17.

### 3.1 Univariate Analysis

Table 1 reports biomarker and self-assessment associations with an unadjusted *p* < 8 · 10^−3^, ordered by p-value, alongside those retained following IQR-based outlier exclusion.

**Table 1:** Biomarker - self-assessment metric association in ascending order based on p-value. *R*^2^ adjusted, direction of the association (Sign), and number of data points used for the fit (*n*) are reported. ^*∗*^ indicates statistical significance after FDR correction.

| **Baseline Analysis Using (***p* < 0.01**)** |  |  |  |  |  |
| **Biomarker** | **Self-Assessment Metric** | ***p*-value** | ***R*<sup>2</sup><sub>adj</sub>** | **Sign** | ***n*** |
|---|---|---|---|---|---|
| *β***-Aminoisobutyric Acid** | **MFI Reduced Motivation** | **1.4 · 10<sup>−5</sup>**<sup>\*</sup> | 0.52 | − | 27 |
| Potassium | MFI Mental Fatigue | 9.0 · 10<sup>−4</sup> | 0.36 | − | 25 |
| Potassium | HAD Depression | 3.3 · 10<sup>−3</sup> | 0.30 | − | 24 |
| 8-OHdG (urine) | MFI Mental Fatigue | 3.7 · 10<sup>−3</sup> | 0.26 | + | 27 |
| Potassium | SF-36 Emotional Well-Being | 4.2 · 10<sup>−3</sup> | 0.28 | + | 25 |
| *α*-Aminoadipic Acid | SF-36 Role-Emotional | 6.0 · 10<sup>−3</sup> | 0.23 | − | 28 |
| Pyroglutamic Acid | HAD Anxiety | 6.1 · 10<sup>−3</sup> | 0.23 | − | 27 |
| Phenylalanine | HAD Depression | 6.4 · 10<sup>−3</sup> | 0.23 | + | 27 |
| 8-OHdG (urine) | MFI Reduced Motivation | 6.4 · 10<sup>−3</sup> | 0.23 | − | 27 |
| % Omega 9s | HAD Anxiety | 6.4 · 10<sup>−3</sup> | 0.23 | − | 27 |
| Potassium | Mental Health Summary | 7.0 · 10<sup>−3</sup> | 0.25 | + | 25 |
| **Associations Retained Following IQR-Based Outlier Exclusion** |  |  |  |  |  |
| *β***-Aminoisobutyric Acid** | **MFI Reduced Motivation** | **1.2 · 10<sup>−5</sup>**<sup>\*</sup> | 0.55 | − | 25 |
| Potassium | MFI Mental Fatigue | 8.9 · 10<sup>−4</sup> | 0.36 | − | 25 |
| Potassium | HAD Depression | 3.3 · 10<sup>−3</sup> | 0.30 | − | 24 |
| Potassium | SF-36 Emotional Well-Being | 4.2 · 10<sup>−3</sup> | 0.28 | + | 25 |
| Potassium | Mental Health Summary | 7.0 · 10<sup>−3</sup> | 0.25 | + | 25 |

Of the 11 associations identified in the baseline analysis, five remained below the threshold following outlier exclusion, with consistent direction of effect.

*β*-aminoisobutyric acid (BAIBA), with mean and standard deviation equal to 0.31 ± 0.12 *μ*mol/dl and reference value < 0.72 *μ*mol/dl, emerged as the only biomarker exhibiting a statistically significant association after FDR correction in the baseline analysis. BAIBA was negatively associated with MFI Reduced Motivation score (*p* = 1.4 · 10^−5^, 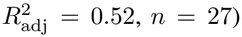. This association remained robust following outlier exclusion, with a modest increase in explained variance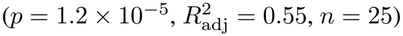.

Notably, potassium, with mean and standard deviation equal to (2.61 ± 0.37) · 10^3^*μ*g/g and reference values [2.220, 3.626] · 10^3^*μ*g/g, showed consistent association across four moderately to strongly correlated mental-health self-assessment metrics: MFI Mental Fatigue, HAD Depression, SF-36 Emotional Well-Being, and Mental Health Summary. Higher potassium concentrations were associated with lower mental fatigue and depression scores and higher emotional well-being and mental health summary score. Although these associations did not meet the predefined FDR-corrected significance criterion, all four remained consistent following IQR-based outlier exclusion, as no outliers were identified in the distribution of potassium concentrations.

### 3.2 Stepwise Analysis

For multivariable linear regression, we report variable selected during first and adjusted model, the number of times those variables has been selected as selection frequency, intercept, coefficients, and adjusted *R*^2^ (mean and standard deviation) across LOO iterations.

#### 3.2.1 Beta-aminoisobutyric Acid and MFI Reduced Motivation

BAIBA was consistently selected as the primary predictor across all LOO iterations (100% selection rate), indicating stability of its association with reduced motivation. The baseline model including BAIBA alone achieves a moderately explanatory power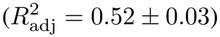, suggesting that BAIBA captures a substantial portion of the variability in the outcome. The addition of BMI in the second step led to a notable improvement in model performance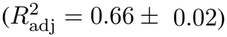, indicating that BMI provides complementary information beyond BAIBA. Despite this adjustment, the coefficient for BAIBA remained relatively stable in magnitude (from −75.0 ± 3.5(*μ*mol/dl)^−1^ to −67.7 ± 4.7(*μ*mol/dl)^−1^), supporting the robustness of its effect and suggesting limited confounding by BMI.

BMI itself entered the model with a consistently positive coefficient (9.7 ± 0.8) · 10^−1^(kg/m^2^)^−1^, representing a physiologically plausible contribution to reduced motivation. The attenuation of the BAIBA coefficient after inclusion of BMI suggested partial shared variance. Overall, the consistency of BAIBA selection and the stability of its coefficients across resampling suggest a potentially meaningful signal warranting further investigation.

#### 3.2.2 Potassium and Mental Health Metrics

Across the explored outcomes, potassium emerged as a frequently selected predictor in the first step of the LOO procedure, with high selection rates ranging from 71% to 96% (Figure 2, left panel). This pattern suggests that potassium captures a recurring signal across multiple domains of mental and fatigue-related outcomes. However, in contrast to the behavior observed for BAIBA, the selection of a second variable lacked stability and varied substantially across outcomes. Different biomarkers were included in the adjusted models, most commonly 8-OHdG and Arachidonic / Eicopentanoic Acid Ratio (AA/EPA), with occasional and inconsistent selection of phenylalanine, cyst(e)ine, or Alpha-Ketoglutaric acid in isolated LOO iterations.

**Figure 1:**
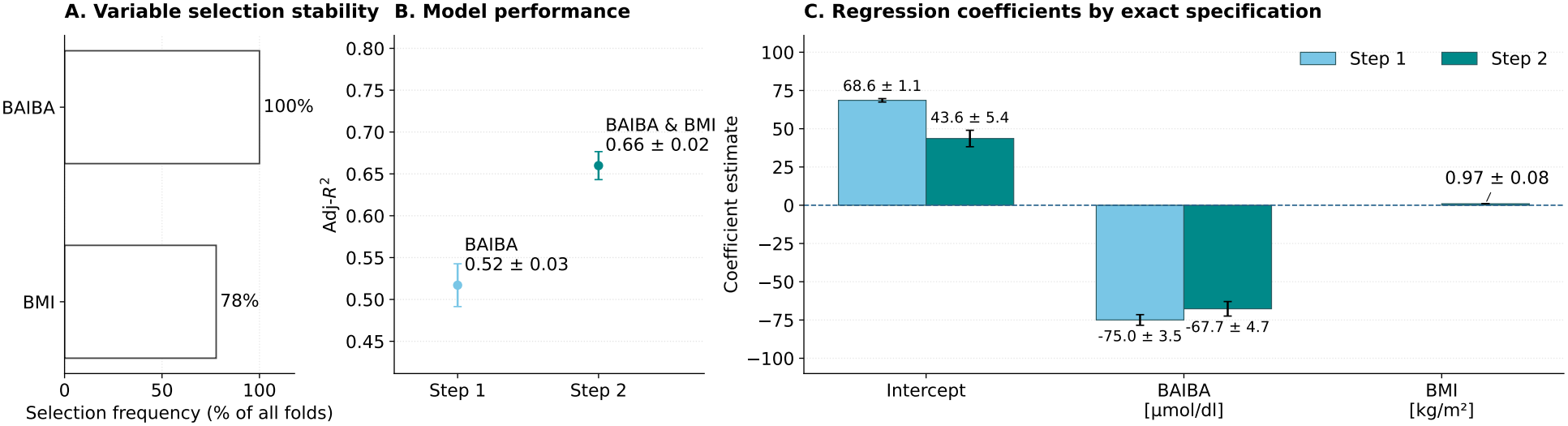
Summary of stepwise model selection for MFI Reduced Motivation. A) BAIBA was consistently selected across all leave-one-out iterations and explained a substantial portion of variance. Inclusion of BMI improved model performance while maintaining a stable BAIBA effect. B) Adjusted *R*^2^ score mean and standard deviation. C) Model coefficients variation for stepwise model.

**Figure 2:**
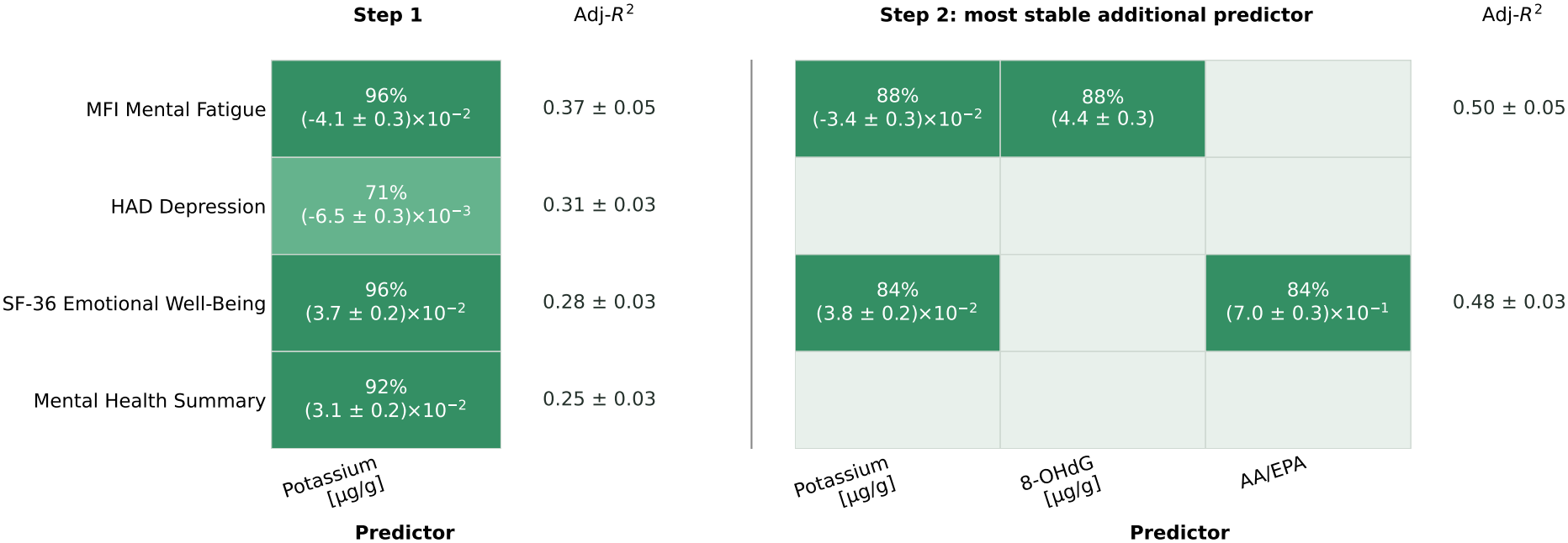
Percentage of selected times across LOO iterations and coefficient mean and standard deviation values emerging from stepwise model selection across outcomes for potassium. In the first step (left panel), potassium was frequently selected across LOO iterations. For example, for MFI Mental Fatigue, potassium was selected in 96% of LOO iterations, with coefficient mean and standard deviation equal to (−4.1 ± 0.3) · 10^−2^(*μ*g/g)^−1^ and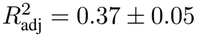. The second step variable selection was heterogeneous across outcomes, with different biomarkers entering the adjusted models. Only the coefficients for the most frequently selected predictors are reported. This pattern highlights the exploratory nature of these findings and the need for further validation.

**Figure 3:**
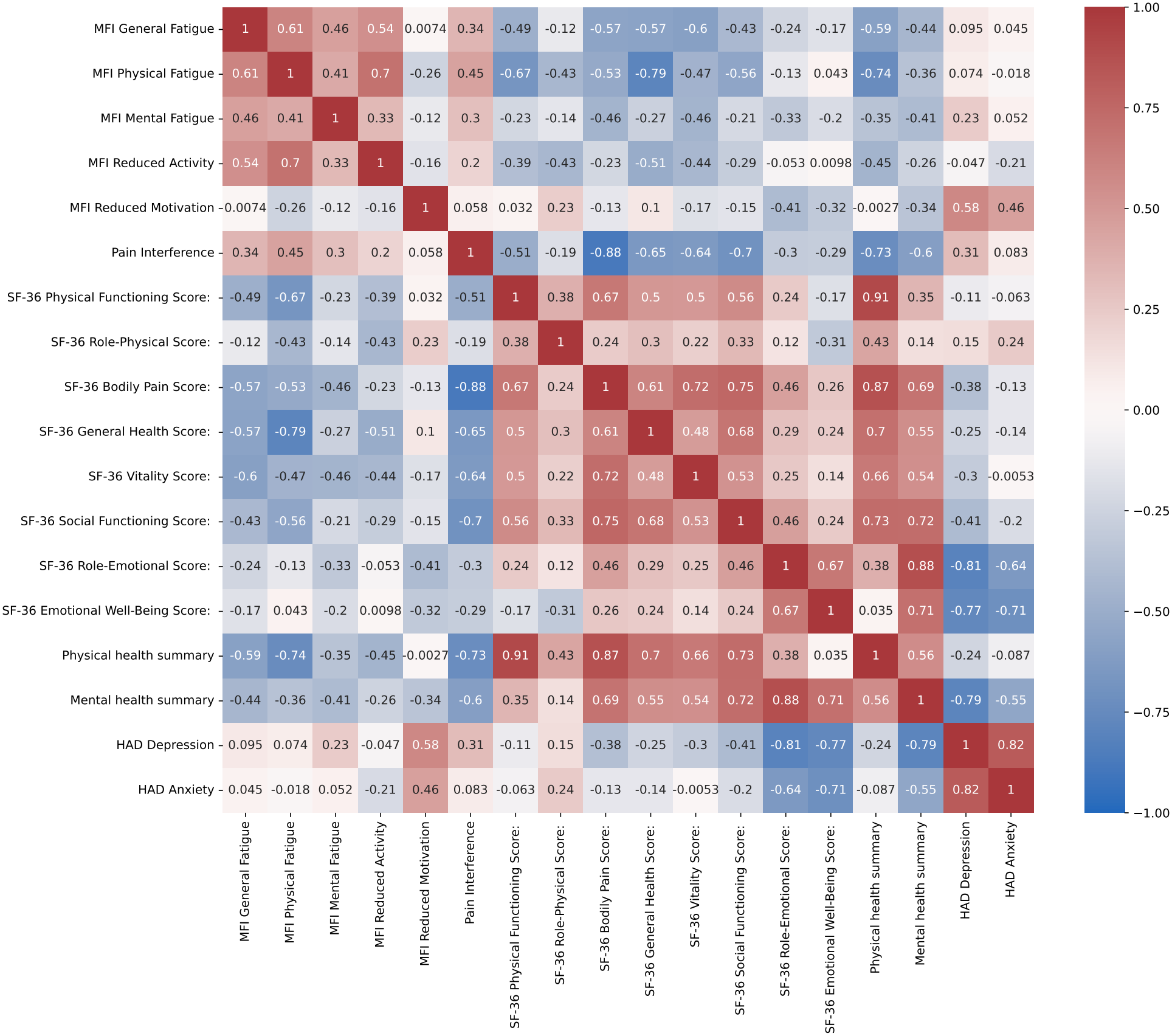
Scale score correlation. Metrics from SF-36, HAD, and MFI scales are on average highly correlated with metrics from the same scale, with exception of MFI Reduced Motivation (significantly associated with BAIBA), which shows higher correlation with HAD Depression and HAD Anxiety.

While the inclusion of additional variables generally led to improvements in model performance (from 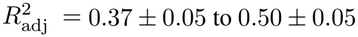 for MFI Mental Fatigue, and from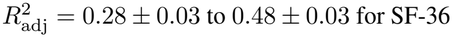 Emotional Well-Being), the lack of consistency in the selected covariates indicated that the underlying relationships are less robust and potentially sensitive to sample composition. Correspondingly, although potassium coefficients remained relatively consistent in direction and magnitude within each outcome, their interpretation is complicated by the instability of the multivariable structure.

Overall, these findings suggest that, despite the frequent selection of potassium as an initial predictor, its role within multivariable models is not as stable as that observed for BAIBA. This variability, together with the dependence on different adjustment variables across outcomes, highlights the exploratory nature of these results and underscores the need for further studies in larger cohorts before drawing definitive conclusions regarding the role of potassium in these domains.

## 4 Discussion

In this exploratory pilot analysis of patients with ME/CFS, BAIBA was the only biomarker that remained significant after FDR correction. Lower BAIBA concentrations were associated with higher scores on the MFI Reduced Motivation domain, identifying BAIBA as the principal signal within this dataset.

BAIBA is a non-proteinogenic amino acid derived from valine and thymine catabolism and is released from skeletal muscle during metabolic stress and physical activity [26]. Experimental studies have demonstrated that BAIBA promotes fatty-acid *β*-oxidation, supports glucose homeostasis, and functions as a muscle-derived signaling metabolite involved in systemic metabolic adaptation [27, 28]. These metabolic functions intersect with leading pathophysiologic models of ME/CFS, which emphasize impaired oxidative metabolism, altered skeletal muscle bioenergetics, mitochondrial dysfunction, and redox dysregulation [16]. Thus, reduced BAIBA may reflect altered muscle-to-systemic metabolic signaling relevant to motivational aspects of fatigue.

Potassium demonstrated consistent nominal associations across several correlated mental-health and fatigue-related outcomes and showed high LOO selection stability in multivariable models. However, potassium did not survive multiple-testing corrections and therefore should be interpreted cautiously as a secondary, hypothesis-generating signal. Mechanistic models of ME/CFS highlight chronic oxidative and nitrosative stress with associated lipid peroxidation and membrane dysfunction [16]. Because membrane integrity is critical for ion channel function and cellular excitability, such abnormalities may influence electrolyte dynamics and muscle physiology. Additionally, routine blood-test analyses have reported lower potassium levels in ME/CFS compared with healthy controls, with potassium further decreasing with longer illness duration, supporting potassium dysregulation as a plausible mechanistic contributor [29].

Oxidative stress markers also appeared among nominal associations. Increased oxidative and nitrosative stress, lipid peroxidation, and impaired antioxidant defences have been consistently reported in ME/CFS [16]. While some studies have measured oxidative DNA damage markers such as 8-OHdG, the present findings were not significant after multiple-testing correction and therefore should be interpreted conservatively.

Several limitations warrant emphasis. The small sample size restricts statistical power and increases vulnerability to type I and type II error. Additionally, missing biomarker data reduced effective sample size in multivariable models, and potential confounding factors such as dietary intake, hydration status, physical activity, and renal handling of electrolytes were not fully characterized. Despite such limitations, strengths include the use of validated multidomain symptom instruments, rigorous false discovery rate correction, and multivariable modeling with LOO stability assessment to reduce sensitivity to influential observations.

Future studies should prioritize replication in larger, independent cohorts with harmonized biospecimen protocols and prospective symptom assessment. Confirmation of the BAIBA-motivational fatigue association would strengthen its candidacy as a biologically meaningful correlate of symptom burden in ME/CFS. Secondary signals involving potassium and oxidative stress markers warrant targeted evaluation.

## 5 Conclusions

In this exploratory analysis, BAIBA emerged as a primary biomarker signal associated with motivational fatigue in ME/CFS after FDR correction. Potassium and oxidative stress markers demonstrated consistent but non-significant associations across correlated mental health domains. These findings generate testable hypotheses and support targeted confirmatory investigations in larger cohorts.

## Data Availability

All data produced in the present study are available upon reasonable request to the authors.

https://github.com/vanessadamario/mecfs-metabolic-symptom-associations

## Data Availability Statement

The data used in this study are not publicly available due to privacy restrictions. Access may be considered on reasonable request.

## Acknowledgements

This study was supported by Nova Southeastern University under the NSU President’s Research Grant for the project titled *“Metabolic Abnormalities, Antioxidant Capacity, and Toxic Exposure in ME/CFS”* (Grant index 335445). This funding source is internal to the authors’ institution. The funder had no role in the design of the study, in the collection, analysis or interpretation of data, in the writing of the manuscript, or in the decision to publish the results. We would like to thank Veronica Tozzo, PhD, and Jorge Cervantes, MD, PhD, for their valuable feedback to this work.

## AI Use Statement

The authors take full responsibility for the originality, accuracy, and integrity of the manuscript. OpenEvidence was used to support the literature review, and all retrieved information was independently verified by the authors. ChatGPT 5.2 was used to assist in refining language and improving the clarity of expression in some portions of the manuscript. The development of Python code was performed manually and then revised by Codex (OpenAI). All modifications to the code were carefully reviewed and validated.

## A Questionnaire Items and Derivation of Study Measures

Item numbers refer to the questionnaire in each subsection. Numbers beside response options indicate their order on the study form. The calculations use the item values stored for scoring, which may differ from the displayed response numbers. Each mean gives equal weight to the listed values.

### A.1 Multidimensional Fatigue Inventory (MFI)

Participants selected the number that best described how true each statement was of how they had been feeling lately. *All items use a seven-point Likert scale from 1 (Yes, that is true) to 7 (No, that is not true)*.

1. I feel fit.
2. Physically I feel only able to do a little.
3. I feel very active.
4. I feel like doing all sorts of nice things.
5. I feel tired.
6. I think I do a lot in a day.
7. When I am doing something, I can keep my thoughts on it.
8. Physically I can take on a lot.
9. I dread having to do things.
10. I think I do very little in a day.
11. I can concentrate well.
12. I am rested.
13. It takes a lot of effort to concentrate on things.
14. Physically I feel I am in a bad condition.
15. I have a lot of plans.
16. I tire easily.
17. I get little done.
18. I don’t feel like doing anything.
19. My thoughts easily wander.
20. Physically I feel I am in an excellent condition.

#### A.1.1 Five MFI Measures

- **MFI General Fatigue**. Mean of items 1, 5, 12 and 16.
- **MFI Physical Fatigue**. Mean of items 2, 8, 14 and 20.
- **MFI Mental Fatigue**. Mean of items 7, 11, 13 and 19.
- **MFI Reduced Activity**. Mean of items 3, 6, 10 and 17.
- **MFI Reduced Motivation**. Mean of items 4, 9, 15 and 18.

### A.2 Pain Inventory

The questionnaire employed a variety of response formats, including Likert-type scales, dichotomous (yes/no) responses, and open-ended text fields.

a Throughout our lives, most of us have had pain from time to time (such as minor headaches, sprains, and toothaches). Have you had pain, other than these everyday kinds of pain during the past 24 hours? *[Yes/No]*
b Would you consider your pain to be widespread and occurring in more than one spot on your body? *[Yes/No]*

*Choose the one number that best describes your pain in the past 24 hours. Each rating is an integer from 0 (no pain) to 10 (worst pain you can imagine)*.

c Pain at its worst
d Pain at its least
e Pain on the average
f Pain you have right now

*Free text responses:*

g Do you take any medications or received any treatments for your pain?
h In the past 24 hours, how much relief have pain treatments or medications provided? (Provide percentage from 0% (no relief) to 100% (complete relief).

*With 0 being does not interfere and 10 being completely interfere, choose the one number that describes how, during the past 24 hours, pain has interfered with your:*

1. General activity
2. Mood
3. Walking ability
4. Normal work
5. Relations with other people
6. Sleep
7. Enjoyment of life

#### A.2.1 Pain Inventory

- **Pain Interference**. Mean of the seven interference ratings 1-7.

### A.3 36-Item Short Form Health Survey (SF-36)

1. In general, would you say your health is: *1 Excellent / 2 Very good / 3 Good / 4 Fair / 5 Poor*
2. Compared to one year ago, how would you rate your health in general now? *1 Much better now than one year ago / 2 Somewhat better now than one year ago / 3 About the same / 4 Somewhat worse now than one year ago / 5 Much worse now than one year ago*

*The following items are about activities you might do during a typical day. Does your health now limit you in these activities? If so, how much? For items 3-12: 1 Yes, limited a lot / 2 Yes, limited a little / 3 No, not limited at all*

3. Vigorous activities, such as running, lifting heavy objects, participating in strenuous sports
4. Moderate activities, such as moving a table, pushing a vacuum cleaner, bowling, or playing golf
5. Lifting or carrying groceries
6. Climbing several flights of stairs
7. Climbing one flight of stairs
8. Bending, kneeling, or stooping
9. Walking more than a mile
10. Walking several blocks
11. Walking one block
12. Bathing or dressing yourself

*During the past 4 weeks, have you had any of the following problems with your work or other regular daily activities as a result of your physical health? For items 13-16. 1 Yes / 2 No*

13. Cut down the amount of time you spent on work or other activities
14. Accomplished less than you would like
15. Were limited in the kind of work or other activities
16. Had difficulty performing the work or other activities (for example, it took extra effort)

*During the past 4 weeks, have you had any of the following problems with your work or other regular daily activities as a result of any emotional problems (such as feeling depressed or anxious)? For Items 17-19. 1 Yes / 2 No*

17. Cut down the amount of time you spent on work or other activities
18. Accomplished less than you would like
19. Didn’t do work or other activities as carefully as usual
20. During the past 4 weeks, to what extent has your physical health or emotional problems interfered with your normal social activities with family, friends, neighbors, or groups? *1 Not at all / 2 Slightly / 3 Moderately / 4 Quite a bit / 5 Extremely*
21. How much bodily pain have you had during the past 4 weeks? *1 None / 2 Very mild / 3 Mild / 4 Moderate / 5 Severe / 6 Very severe*
22. During the past 4 weeks, how much did pain interfere with your normal work (including both work outside the home and housework)? *1 Not at all / 2 A little bit / 3 Moderately / 4 Quite a bit / 5 Extremely*

*These questions are about how you feel and how thing have been with you during the past four weeks. For each question, please give one answer that comes closest to the way you have been feeling. For items 23–31: 1 All of the time / 2 Most of the time / 3 A good bit of the time / 4 Some of the time / 5 A little of the time / 6 None of the time*

23. Did you feel full of pep?
24. Have you been a very nervous person?
25. Have you felt so down in the dumps that nothing could cheer you up?
26. Have you felt calm and peaceful?
27. Did you have a lot of energy?
28. Have you felt downhearted and blue?
29. Did you feel worn out?
30. Have you been a happy person?
31. Did you feel tired?
32. During the past 4 weeks, how much of the time has your physical health or emotional problems interfered with your social activities (like visiting with friends, relatives, etc.)? *1 All of the time / 2 Most of the time / 3 Some of the time / 4 A little of the time / 5 None of the time*

*How true or false is each of the following statements for you? For items 33–36: 1 Definitely true / 2 Mostly true / 3 Don’t know / 4 Mostly false / 5 Definitely false*

33. I seem to get sick a little easier than other people
34. I am as healthy as anybody I know
35. I expect my health to get worse
36. My health is excellent

#### A.3.1 SF-36 Derived Metrics

- **SF-36 Physical Functioning**. Mean of items 3 to 12 included.
- **SF-36 Bodily Pain**. Mean of items 21 and 22.
- **SF-36 Role Physical**. Mean of items 13 to 16 included.
- **SF-36 Vitality**. Mean of items 23, 27, 29 and 31.
- **SF-36 General Health**. Mean of items 1, 33, 34, 35 and 36.
- **SF-36 Emotional Well-Being**. Mean of items 24, 25, 26, 28 and 30.
- **SF-36 Social Functioning**. Mean of items 20 and 32.
- **SF-36 Role Emotional**. Mean of items 17-19 included.
- **Mental Health Summary**. Mean of SF-36 Vitality, SF-36 Social Functioning, SF-36 Role-Emotional, and SF-36 Emotional Well-Being scores.
- **Physical Health Summary**. Mean of SF-36 Physical Functioning, SF-36 Role-Physical, SF-36 Bodily Pain, and SF-36 General Health scores.

### A.4 Hospital Anxiety and Depression Scale (HAD)

*Participants selected the response closest to how they had felt over the past week. Each item has four response options in the order shown*.

1. I feel tense or “wound up”. *1 Most of the time / 2 A lot of the time / 3 Time to time, occasionally / 4 Not at all*
2. I still enjoy the things I used to enjoy. *1 Definitely as much / 2 Not quite so much / 3 Only a little / 4 Hardly at all*
3. I get a sort of frightened feeling as if something awful is about to happen. *1 Very definitely & quite badly / 2 Yes, but not too badly / 3 A little, but it doesn’t worry me / 4 Not at all*
4. I can laugh and see the funny side of things. *1 As much as I always could / 2 Not quite so much now / 3 Definitely not so much now / 4 Not at all*
5. Worrying thoughts go through my mind. *1 A great deal of the time / 2 A lot of the time / 3 From time to time, but not too often / 4 Only occasionally*
6. I feel cheerful. *1 Not at all / 2 Not often / 3 Sometimes / 4 Most of the time*
7. I can sit at ease and feel relaxed. *1 Definitely / 2 Usually / 3 Not often / 4 Not at all*
8. I feel as if I am slowed down. *1 Nearly all the time / 2 Very often / 3 Sometimes / 4 Not at all*
9. I get a sort of frightened feeling like “butterflies” in the stomach. *1 Not at all / 2 Occasionally / 3 Quite often / 4 Very often*
10. I have lost interest in my appearance.*1 Definitely / 2 I don’t take so much care as I should / 3 I may not take quite as much care / 4 I take just as much care as ever*
11. I feel restless as if I have to be on the move. *1 Very much indeed / 2 Quite a lot / 3 Not very much / 4 Not at all*
12. I look forward with enjoyment to things. *1 As much as I ever did / 2 Rather less than I used to / 3 Definitely less than I used to / 4 Hardly at all*
13. I get sudden feelings of panic. *1 Very often indeed / 2 Quite often / 3 Not very often / 4 Not at all*
14. I can enjoy a good book or radio or TV program. *1 Often / 2 Sometimes / 3 Not often / 4 Very seldom*

#### A.4.1 HAD Derived Metrics

- **HAD Anxiety**. Sum of items 1, 3, 5, 7, 9, 11 and 13.
- **HAD Depression**. Sum of items 2, 4, 6, 8, 10, 12 and 14.

## B Descriptive Statistics for Biomarkers and Clinical Questionnaire Scores

In Table A1, descriptive statistics metrics of biomarkers in Table 1 are reported.

**Table A1:** Biomarker descriptive statistics. Biomarker name [unit of measure] and reference values from Genova Diagnostics. Statistics: *n* number of data points, mean and standard deviation, and first/third quartiles (Q1 – Q3), min and max value in the sample.

| **Biomarker** | **Reference** | *n* | **Mean - STD** | **Q1 - Q3** | **min-max** |
|---|---|---|---|---|---|
| *β*-Aminoisobutyric Acid [*μ*mol/dl] | <0.72 | 27 | 0.31±0.12 | 0.24–0.37 | 0.16–0.64 |
| Potassium [*μ*g/g] | 2220–3626 | 25 | 2607±368 | 2344.5–2882 | 1960–3516 |
| 8-OHdG (urine) [*μ*g/g] | <15 | 27 | 5.85±2.40 | 4–7 | 2–12 |
| Phenylalanine [*μ*mol/dl] | 6.07–17.46 | 27 | 8.87±2.11 | 7.75–9.13 | 6.43–16.56 |
| Pyroglutamic Acid [mmol/mol] | 16–34 | 27 | 27.81±8.78 | 22–31 | 20–57 |

In Table A2, patient-reported measures of fatigue through the 18 metrics used in the study are reported.

**Table A2:** Scale score descriptive statistics. Self-assessment validated scale, score name, range (minimum and maximum possible values). Statistics: *n* number of data points, mean and standard deviation, and first/third quartiles (Q1 – Q3).

| **Scale** | **Scores** | **Range** | **n** | **Mean - STD** | **Q1 - Q3** |
|---|---|---|---|---|---|
| MFI | General Fatigue | 0–100 | 28 | 90.33±13.23 | 83.33–100 |
| MFI | Physical Fatigue | 0–100 | 28 | 80.21±19.66 | 70.83–95.83 |
| MFI | Mental Fatigue | 0–100 | 28 | 64.58±23.36 | 51.04–82.29 |
| MFI | Reduced Activity | 0–100 | 28 | 77.23±20.27 | 63.54–95.83 |
| MFI | Reduced Motivation | 0–100 | 28 | 44.79±12.51 | 37.50–50.00 |
| SF-36 | Physical Functioning | 0–100 | 28 | 42.94±28.62 | 15.00–72.5 |
| SF-36 | Role-Physical | 0–100 | 28 | 5.36±20.81 | 0.00–0.00 |
| SF-36 | Bodily Pain | 0–100 | 28 | 40.63±25.65 | 22.50–57.50 |
| SF-36 | General Health | 0–100 | 28 | 26.61±19.05 | 15.00–35.00 |
| SF-36 | Vitality | 0–100 | 28 | 15.18±14.69 | 1.25–20.00 |
| SF-36 | Social Functioning | 0–100 | 28 | 33.48±24.07 | 12.50–59.38 |
| SF-36 | Role-Emotional | 0–100 | 28 | 55.95±48.05 | 0–100 |
| SF-36 | Emotional Well-Being | 0–100 | 28 | 63.26±24.20 | 52.00–83.00 |
| HAD | Depression | 0–21 | 27 | 7.29±4.34 | 4.00–11.00 |
| HAD | Anxiety | 0–21 | 28 | 7.79±4.01 | 4.00–10.00 |
|  | Pain Interference | 0–10 | 28 | 5.19±2.72 | 2.64–7.54 |
|  | Physical Health Summary | 0–100 | 28 | 28.88±18.07 | 18.13–39.69 |
|  | Mental Health Summary | 0–100 | 28 | 41.97±21.33 | 23.25–62.47 |

